# Prior Acute-Care Use and Costs Across Selective Serotonin Reuptake Inhibitor Adherence Trajectories in Adults With Major Depressive Disorder

**DOI:** 10.64898/2026.12.08.26369960

**Authors:** Mu-Chun Chiu, Tien Hoang Tran

## Abstract

**Background and Objective:** Annual measures of antidepressant adherence do not distinguish when patients begin to experience treatment gaps. Whether prior acute-care utilization is associated with distinct adherence patterns and how healthcare costs differ across these patterns remain unclear. We identified selective serotonin reuptake inhibitor (SSRI) adherence trajectories, examined their associations with prior acute-care utilization, and compared healthcare costs across trajectory groups during the first year of treatment.

**Methods:** This retrospective cohort study used IQVIA PharMetrics^®^ Plus Closed Health Plan data (2016–2024) for adults aged 18–64 years with major depressive disorder initiating SSRIs. Group-based trajectory modeling identified adherence patterns using monthly proportions of days covered by SSRI. Multinomial logistic regression examined associations between prior acute-care utilization and trajectory membership. Two-part models estimated adjusted annual healthcare costs, including insurer and patient payments, in 2025 US dollars. Regression models adjusted for demographic and clinical characteristics.

**Results:** Among 19,600 patients, four adherence trajectories were identified: sustained high adherence (26.1%), early decline (33.5%), later decline (15.3%), and gradual decline (25.2%). Compared with patients with no prior acute-care episodes, those with at least five episodes had higher odds of early decline versus sustained high adherence (adjusted odds ratio, 3.88; 95% CI, 3.19–4.71). Compared with the sustained high-adherence group, all three declining adherence groups had higher emergency department costs (by $288–$415) and lower outpatient pharmacy costs (by $1,418–$2,718). The early-decline group had $3,620 lower total healthcare costs (95% CI for the difference, −$4,396 to −$2,844), despite $757 higher inpatient costs (95% CI, $82–$1,432). Total costs were also lower in the later-decline group, whereas the difference for the gradual-decline group was not statistically significant.

**Conclusions:** Frequent prior acute-care utilization was associated with declining SSRI adherence. Patients with declining adherence had higher emergency department costs and lower outpatient pharmacy costs, but differences in total healthcare costs varied across trajectories.

## Introduction

Maintaining antidepressant adherence remains a challenge in the treatment of major depressive disorder (MDD). Poor antidepressant adherence has been associated with a greater risk of relapse and recurrence, lower remission rates, and greater healthcare utilization.^1^ Selective serotonin reuptake inhibitors (SSRIs) are commonly prescribed for MDD, and clinical guidelines recommend continuing antidepressant treatment for at least 6 months after remission.^2–4^ However, in a US claims study of 527,907 patients with MDD, the proportion of patients adherent to their initial antidepressant decreased from 41% at 3 months to 21% at 12 months.^5^

Conventional adherence measures, such as annual proportion of days covered (PDC), do not distinguish early from later declines in adherence. Previous studies have identified distinct longitudinal patterns of antidepressant adherence. ^6–10^ Distinguishing early from later declines in adherence may help determine when additional follow-up is needed, while examining baseline factors associated with these patterns may help identify which patients need closer follow-up.^6,10^. Prior acute-care utilization is available at SSRI initiation and may reflect clinical complexity, competing healthcare needs, or difficulties maintaining outpatient treatment. Although previous studies have examined associations between acute-care utilization and medication adherence, findings have varied across populations and settings.^11–15^ Our previous study found that more frequent acute-care utilization before SSRI initiation was associated with lower annual adherence and shorter persistence among adults with MDD.^16^ Whether the frequency of acute-care utilization before SSRI initiation is associated with distinct patterns of subsequent adherence remains unclear.

The relationship between antidepressant adherence and healthcare costs may differ by type of service. Ta and colleagues reported higher medical costs and lower pharmacy costs among patients who were nonadherent or nonpersistent to antidepressants, with no statistically significant difference in total healthcare costs.^17^ Gauthier and colleagues also reported differences in healthcare costs across antidepressant treatment patterns among US adults with MDD.^18^ In an Australian cohort, Park and colleagues found that longitudinal adherence patterns revealed associations with healthcare costs that were not apparent from conventional adherence measures.^19^ However, how total and service-specific healthcare costs differ across first-year SSRI adherence trajectories among commercially insured US adults with MDD remains insufficiently characterized. Comparing inpatient, emergency department (ED), outpatient medical, and outpatient pharmacy costs across adherence trajectories reveals differences in acute-care and outpatient spending that total healthcare costs may mask.

This study aimed to identify first-year SSRI adherence trajectories among adults with MDD, examine the association between the frequency of prior acute-care utilization and trajectory membership, and compare total and service-specific healthcare costs across trajectory groups during the same follow-up period.

## Methods

### Study Design and Data Source

We conducted a retrospective new-user cohort study using the 25% random sample of the IQVIA PharMetrics^®^ Plus Closed Health Plan database, which included approximately 28 million individuals. The database contains fully adjudicated medical and pharmacy claims and enrollment information, primarily from commercial health plans. The study period was January 1, 2016, through December 31, 2024. The study followed the Strengthening the Reporting of Observational Studies in Epidemiology (STROBE) guidelines.^20^ The University of Maryland, Baltimore, Institutional Review Board deemed that this study was exempt (HP-00118657). Analyses were conducted in 2026.

### Study Population

The cohort included adults aged 18 to 64 years who initiated an SSRI between January 1, 2017, and December 31, 2023. The index date was the first eligible outpatient dispensing of citalopram, escitalopram, fluoxetine, fluvoxamine, paroxetine, or sertraline following one year without antidepressant dispensing.^21^ The baseline period included the 365 days before the index date, and the follow-up period included the index date and the subsequent 364 days. Patients were required to have continuous medical and pharmacy enrollment throughout both periods.

Patients were required to meet a claims-based definition of MDD during the year before the index date, defined as at least one inpatient or emergency department (ED) encounter or at least two outpatient encounters on different dates with an MDD diagnosis (International Classification of Diseases, Tenth Revision, Clinical Modification [ICD-10-CM] codes F32.* and F33.*).^22^ At least one qualifying MDD diagnosis was required within 90 days before SSRI initiation. A previous validation study of a similar claims-based definition of depression reported a sensitivity of 61.4%, specificity of 94.3%, positive predictive value of 69.7%, and negative predictive value of 92.0% against medical chart data.^23^ We excluded patients with bipolar disorder, schizophrenia, or schizoaffective disorder at baseline (ICD-10-CM codes F31.*, F20.*, and F25.*, respectively).^5^ We also excluded patients with invalid index dispensing dates or days supplied, multiple SSRIs dispensed on the index date, or missing age or sex.^5^

### Primary Exposure: Baseline Acute-Care Utilization

The primary exposure for the trajectory membership analysis was the number of all-cause acute-care episodes during baseline. Acute-care episodes included ED visits and inpatient admissions. ED visits occurring on the day of an inpatient admission or the day before were counted as part of the admission rather than as separate episodes. Detailed claims-based definitions are provided in Supplementary Table S1.^24^ Patients were categorized according to the number of baseline acute-care episodes, as 0, 1–2, 3–4, or at least 5.

### Selective Serotonin Reuptake Inhibitors Adherence Trajectory Model

SSRI adherence was measured using the proportion of days covered (PDC) within each of 12 nonoverlapping monthly intervals during the one-year follow-up period ^6,25^. For each interval, PDC was calculated as the number of days covered by any SSRI divided by the total number of days in that interval. When dispensings of the same SSRI overlapped, the overlapping supply was carried forward. Overlapping coverage across different SSRIs was counted only once. Switching between SSRIs was considered continued class-level coverage ^6,25^.

To characterize changes in SSRI adherence over time, we used group-based trajectory modeling (GBTM) with a censored normal distribution.^7,8,26^ We evaluated 12 candidate models with one to six trajectory groups, each specified using quadratic or cubic functions of time. We compared model fit using the Akaike information criterion (AIC) and Bayesian information criterion (BIC) and examined assigned group sizes and average posterior probabilities.^8,26^ We retained the four-group cubic model for parsimony and interpretability. After model selection, we assigned each patient to the trajectory group with the highest posterior membership probability and labeled the groups according to their observed monthly PDC patterns (Figure 1). Supplementary Tables S4 and S5 report candidate model fit and classification diagnostics.

**Figure 1.**
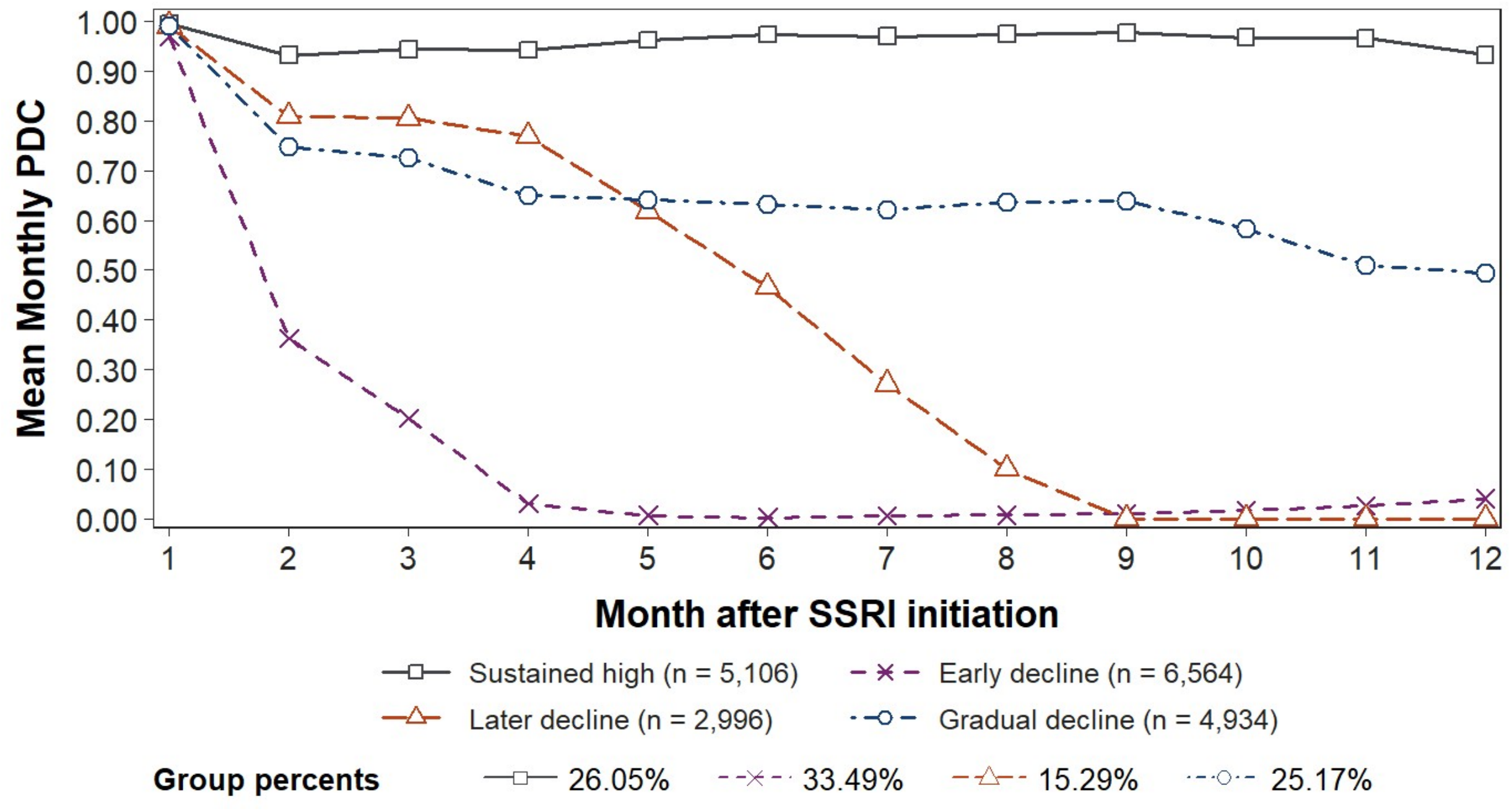
Group-Based Trajectories of Monthly SSRI Adherence During the First Year After Initiation Among Adults With Major Depressive Disorder (N = 19,600) Lines represent observed mean monthly proportions of days covered (PDC) among patients assigned to each trajectory group based on their highest posterior membership probability from the four-group cubic model. The lines represent observed group means rather than model-fitted trajectories.

### Baseline Covariates

Baseline covariates were measured during the year before SSRI initiation, except for treatment characteristics, which were assessed on the index date. Detailed definitions and codes are provided in Supplementary Table S1. Demographic characteristics included age, sex, geographic region, insurance plan type, and index year. Treatment characteristics included the initiating SSRI and initial days supplied. Healthcare utilization and medication history included outpatient visit days and the number of distinct therapeutic drug classes.^27^ Nonpsychiatric comorbidity burden was measured using an unweighted count of 34 conditions identified through the AHRQ Elixhauser Comorbidity algorithm, excluding depression, psychoses, alcohol-related disorders, and drug-related disorders.^28,29^. Anxiety, substance use disorder, suicidal ideation or self-harm, chronic pain, and migraine were included as separate clinical covariates.^2,30^

### Healthcare Costs

Healthcare costs were measured as all-cause allowed amounts, including insurer and patient payments, during the one-year follow-up period. All costs were adjusted to 2025 US dollars using the medical care component of the Consumer Price Index.^31^.

Total healthcare costs combined total medical and outpatient pharmacy costs. Total medical costs comprised inpatient, ED, and outpatient medical costs. Outpatient medical costs were calculated by subtracting inpatient, ED, and outpatient pharmacy costs from total healthcare costs for each patient. Outpatient pharmacy costs included all outpatient prescription medications.

### Statistical Analysis

Baseline characteristics were summarized overall and by SSRI adherence trajectory group using means and standard deviations (SD) or medians and interquartile ranges for continuous variables, and counts and percentages for categorical variables. Trajectory membership was treated as fixed in subsequent regression analyses.^32^

We used multinomial logistic regression to examine the association between baseline acute-care utilization and membership in the four adherence trajectory groups. This approach was selected because trajectory membership was a categorical outcome without a natural ordering.^6,10^ Sustained high adherence was the reference trajectory, and patients with no baseline acute-care episodes served as the reference exposure group. Models adjusted for age, sex, geographic region, insurance plan type, index year, nonpsychiatric Elixhauser condition count, anxiety, substance use disorder, suicidal ideation or self-harm, chronic pain, and migraine. Restricted cubic splines were used for age and nonpsychiatric comorbidity count.^33^ Adjusted odds ratios and 95% confidence intervals (CIs) were estimated, and a global Wald test assessed the association between baseline acute-care frequency and trajectory membership.

Model-standardized probabilities of trajectory membership were estimated for each baseline acute-care utilization category by averaging predictions over the observed covariate distribution.^34^ Probability differences were expressed in percentage points relative to patients with no baseline acute-care episodes.

We compared healthcare costs across adherence trajectory groups during the same one-year follow-up period. To accommodate cost outcomes with zero values and right-skewed positive values, we used two-part models consisting of logistic regression for the probability of incurring any costs and gamma regression with a log link for positive costs.^35^ Trajectory membership was the main explanatory variable, with sustained high adherence as the reference group. Predictions from both parts were combined to estimate adjusted mean costs standardized to the observed covariate distribution. Models were adjusted for the same demographic and clinical covariates as the trajectory membership analysis.

Adjusted mean cost differences and cost ratios were estimated for each trajectory group relative to the sustained high-adherence group. Confidence intervals were estimated using the delta method. P values corresponded to tests of whether the adjusted cost ratios differed from 1. Separate models were fitted for total healthcare costs and each cost category. Adjusted mean costs for individual categories may therefore not sum to adjusted total costs. Analyses were conducted using SAS version 9.4 (SAS Institute Inc., Cary, NC, USA).

## Results

### Cohort Characteristics and Adherence Trajectories

The study cohort included 19,600 adults with MDD initiating an SSRI (Supplementary Figure S2). The mean age was 35.3 years (SD, 13.8), and 65.6% of patients were female. During the baseline period, 9,125 patients (46.56%) had no acute-care episodes, 7,033 (35.88%) had 1-2 episodes, 2,014 (10.28%) had 3-4 episodes, and 1,428 (7.29%) had at least 5 episodes (**Table 1**).

**Table 1.**
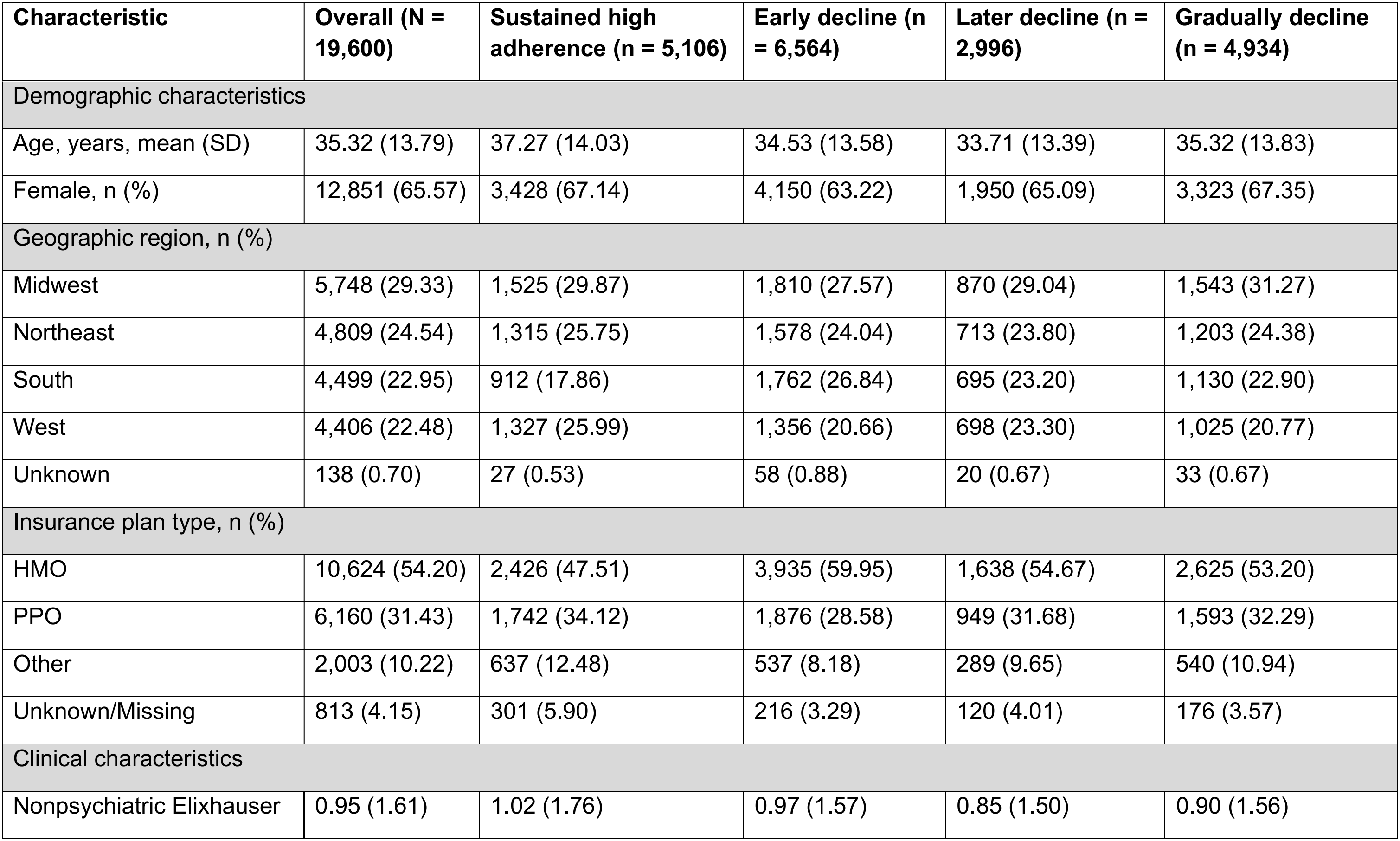
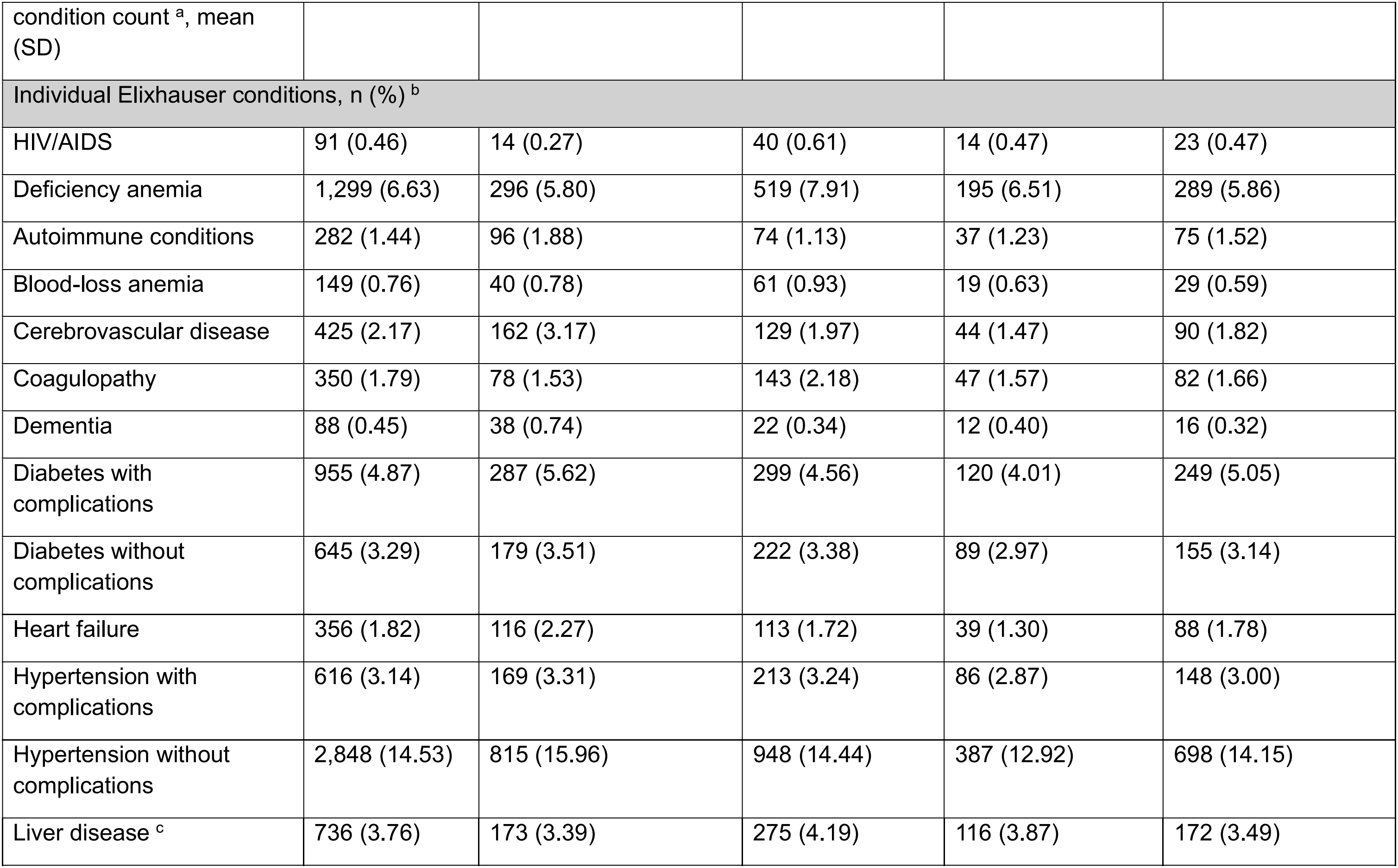
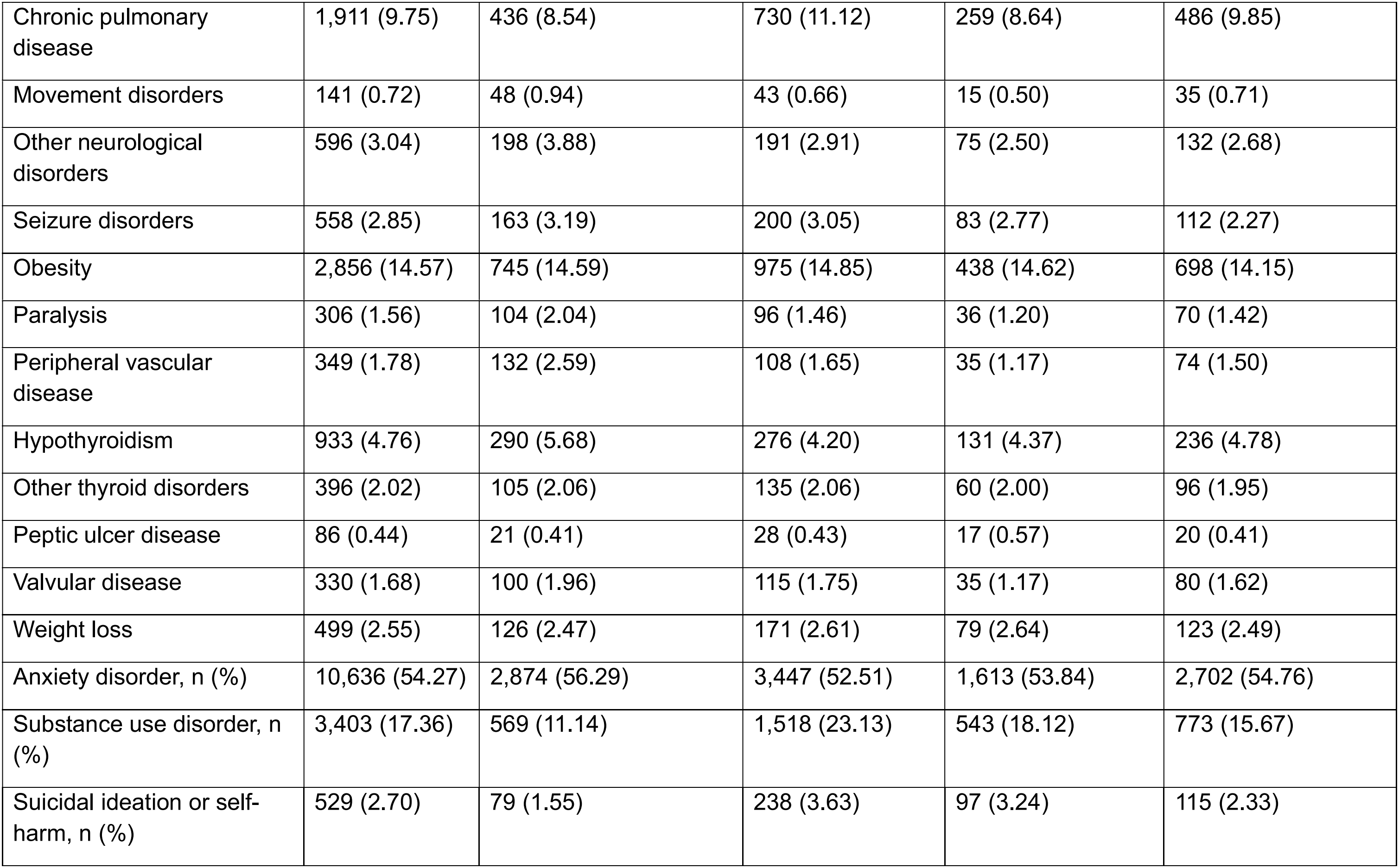
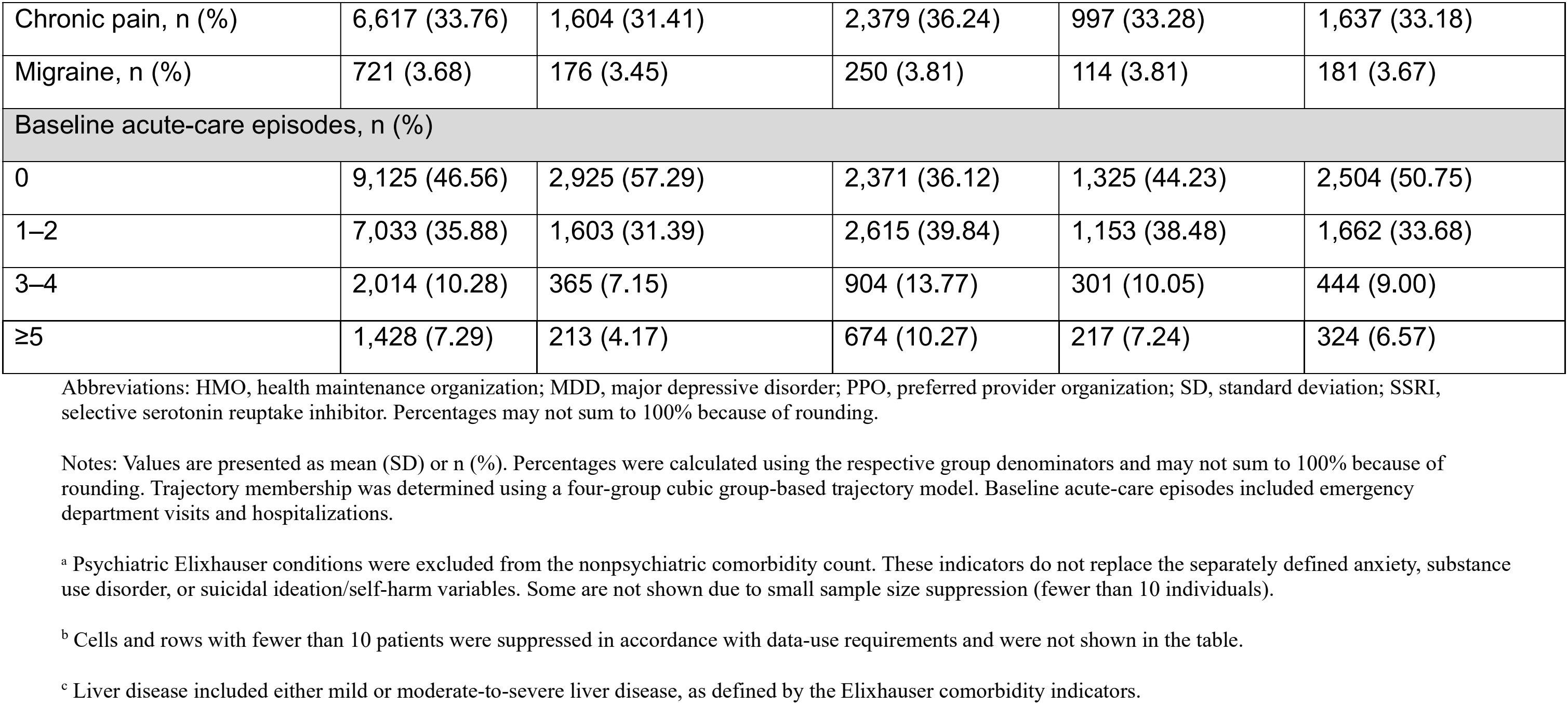
Baseline Characteristics by SSRI Adherence Trajectory Among Adults With Major Depressive Disorder Between 2016-2024.

| **Characteristic** | **Overall (N = 19,600)** | **Sustained high adherence (n = 5,106)** | **Early decline (n = 6,564)** | **Later decline (n = 2,996)** | **Gradually decline (n = 4,934)** |
|---|---|---|---|---|---|
| Demographic characteristics |  |  |  |  |  |
| Age, years, mean (SD) | 35.32 (13.79) | 37.27 (14.03) | 34.53 (13.58) | 33.71 (13.39) | 35.32 (13.83) |
| Female, n (%) | 12,851 (65.57) | 3,428 (67.14) | 4,150 (63.22) | 1,950 (65.09) | 3,323 (67.35) |
| Geographic region, n (%) |  |  |  |  |  |
| Midwest | 5,748 (29.33) | 1,525 (29.87) | 1,810 (27.57) | 870 (29.04) | 1,543 (31.27) |
| Northeast | 4,809 (24.54) | 1,315 (25.75) | 1,578 (24.04) | 713 (23.80) | 1,203 (24.38) |
| South | 4,499 (22.95) | 912 (17.86) | 1,762 (26.84) | 695 (23.20) | 1,130 (22.90) |
| West | 4,406 (22.48) | 1,327 (25.99) | 1,356 (20.66) | 698 (23.30) | 1,025 (20.77) |
| Unknown | 138 (0.70) | 27 (0.53) | 58 (0.88) | 20 (0.67) | 33 (0.67) |
| Insurance plan type, n (%) |  |  |  |  |  |
| HMO | 10,624 (54.20) | 2,426 (47.51) | 3,935 (59.95) | 1,638 (54.67) | 2,625 (53.20) |
| PPO | 6,160 (31.43) | 1,742 (34.12) | 1,876 (28.58) | 949 (31.68) | 1,593 (32.29) |
| Other | 2,003 (10.22) | 637 (12.48) | 537 (8.18) | 289 (9.65) | 540 (10.94) |
| Unknown/Missing | 813 (4.15) | 301 (5.90) | 216 (3.29) | 120 (4.01) | 176 (3.57) |
| Clinical characteristics |  |  |  |  |  |
| Nonpsychiatric Elixhauser condition count<sup>a</sup>, mean (SD) | 0.95 (1.61) | 1.02 (1.76) | 0.97 (1.57) | 0.85 (1.50) | 0.90 (1.56) |
| Individual Elixhauser conditions, n (%)<sup>b</sup> |  |  |  |  |  |
| HIV/AIDS | 91 (0.46) | 14 (0.27) | 40 (0.61) | 14 (0.47) | 23 (0.47) |
| Deficiency anemia | 1,299 (6.63) | 296 (5.80) | 519 (7.91) | 195 (6.51) | 289 (5.86) |
| Autoimmune conditions | 282 (1.44) | 96 (1.88) | 74 (1.13) | 37 (1.23) | 75 (1.52) |
| Blood-loss anemia | 149 (0.76) | 40 (0.78) | 61 (0.93) | 19 (0.63) | 29 (0.59) |
| Cerebrovascular disease | 425 (2.17) | 162 (3.17) | 129 (1.97) | 44 (1.47) | 90 (1.82) |
| Coagulopathy | 350 (1.79) | 78 (1.53) | 143 (2.18) | 47 (1.57) | 82 (1.66) |
| Dementia | 88 (0.45) | 38 (0.74) | 22 (0.34) | 12 (0.40) | 16 (0.32) |
| Diabetes with complications | 955 (4.87) | 287 (5.62) | 299 (4.56) | 120 (4.01) | 249 (5.05) |
| Diabetes without complications | 645 (3.29) | 179 (3.51) | 222 (3.38) | 89 (2.97) | 155 (3.14) |
| Heart failure | 356 (1.82) | 116 (2.27) | 113 (1.72) | 39 (1.30) | 88 (1.78) |
| Hypertension with complications | 616 (3.14) | 169 (3.31) | 213 (3.24) | 86 (2.87) | 148 (3.00) |
| Hypertension without complications | 2,848 (14.53) | 815 (15.96) | 948 (14.44) | 387 (12.92) | 698 (14.15) |
| Liver disease<sup>c</sup> | 736 (3.76) | 173 (3.39) | 275 (4.19) | 116 (3.87) | 172 (3.49) |
| Chronic pulmonary disease | 1,911 (9.75) | 436 (8.54) | 730 (11.12) | 259 (8.64) | 486 (9.85) |
| Movement disorders | 141 (0.72) | 48 (0.94) | 43 (0.66) | 15 (0.50) | 35 (0.71) |
| Other neurological disorders | 596 (3.04) | 198 (3.88) | 191 (2.91) | 75 (2.50) | 132 (2.68) |
| Seizure disorders | 558 (2.85) | 163 (3.19) | 200 (3.05) | 83 (2.77) | 112 (2.27) |
| Obesity | 2,856 (14.57) | 745 (14.59) | 975 (14.85) | 438 (14.62) | 698 (14.15) |
| Paralysis | 306 (1.56) | 104 (2.04) | 96 (1.46) | 36 (1.20) | 70 (1.42) |
| Peripheral vascular disease | 349 (1.78) | 132 (2.59) | 108 (1.65) | 35 (1.17) | 74 (1.50) |
| Hypothyroidism | 933 (4.76) | 290 (5.68) | 276 (4.20) | 131 (4.37) | 236 (4.78) |
| Other thyroid disorders | 396 (2.02) | 105 (2.06) | 135 (2.06) | 60 (2.00) | 96 (1.95) |
| Peptic ulcer disease | 86 (0.44) | 21 (0.41) | 28 (0.43) | 17 (0.57) | 20 (0.41) |
| Valvular disease | 330 (1.68) | 100 (1.96) | 115 (1.75) | 35 (1.17) | 80 (1.62) |
| Weight loss | 499 (2.55) | 126 (2.47) | 171 (2.61) | 79 (2.64) | 123 (2.49) |
| Anxiety disorder, n (%) | 10,636 (54.27) | 2,874 (56.29) | 3,447 (52.51) | 1,613 (53.84) | 2,702 (54.76) |
| Substance use disorder, n (%) | 3,403 (17.36) | 569 (11.14) | 1,518 (23.13) | 543 (18.12) | 773 (15.67) |
| Suicidal ideation or self-harm, n (%) | 529 (2.70) | 79 (1.55) | 238 (3.63) | 97 (3.24) | 115 (2.33) |
| Chronic pain, n (%) | 6,617 (33.76) | 1,604 (31.41) | 2,379 (36.24) | 997 (33.28) | 1,637 (33.18) |
| Migraine, n (%) | 721 (3.68) | 176 (3.45) | 250 (3.81) | 114 (3.81) | 181 (3.67) |
| Baseline acute-care episodes, n (%) |  |  |  |  |  |
| 0 | 9,125 (46.56) | 2,925 (57.29) | 2,371 (36.12) | 1,325 (44.23) | 2,504 (50.75) |
| 1–2 | 7,033 (35.88) | 1,603 (31.39) | 2,615 (39.84) | 1,153 (38.48) | 1,662 (33.68) |
| 3–4 | 2,014 (10.28) | 365 (7.15) | 904 (13.77) | 301 (10.05) | 444 (9.00) |
| ≥5 | 1,428 (7.29) | 213 (4.17) | 674 (10.27) | 217 (7.24) | 324 (6.57) |

Abbreviations: HMO, health maintenance organization; MDD, major depressive disorder; PPO, preferred provider organization; SD, standard deviation; SSRI, selective serotonin reuptake inhibitor. Percentages may not sum to 100% because of rounding.
Notes: Values are presented as mean (SD) or n (%). Percentages were calculated using the respective group denominators and may not sum to 100% because of rounding. Trajectory membership was determined using a four-group cubic group-based trajectory model. Baseline acute-care episodes included emergency department visits and hospitalizations.
<sup>a</sup> Psychiatric Elixhauser conditions were excluded from the nonpsychiatric comorbidity count. These indicators do not replace the separately defined anxiety, substance use disorder, or suicidal ideation/self-harm variables. Some are not shown due to small sample size suppression (fewer than 10 individuals).
<sup>b</sup> Cells and rows with fewer than 10 patients were suppressed in accordance with data-use requirements and were not shown in the table.
<sup>c</sup> Liver disease included either mild or moderate-to-severe liver disease, as defined by the Elixhauser comorbidity indicators.

The four-group cubic model had a larger minimum assigned group size and a higher minimum group-specific average posterior probability than the five- and six-group quadratic models, although the latter models had lower BIC values (Supplementary Tables S4 and S5). The four trajectory groups were sustained high adherence (n = 5,106, 26.05%), early decline (n = 6,564, 33.49%), later decline (n = 2,996, 15.29%), and gradual decline adherence (n = 4,934, 25.17%). Mean monthly PDC remained high throughout follow-up in the sustained high-adherence group, declined sharply shortly after initiation in the early-decline group, and declined later in treatment in the later-decline group. The gradual-decline group maintained intermediate PDC through the end of follow-up (**Figure 1**).

Baseline acute-care utilization differed across trajectory groups, with at least 5 episodes recorded in 4.17% of the sustained high-adherence group and 10.27% of the early-decline group. Substance use disorder was also more common in the early-decline group than in the sustained high-adherence group (23.13% vs 11.14%). Mean nonpsychiatric Elixhauser counts were 0.97 and 1.02, respectively (**Table 1**).

### Baseline Acute-Care Utilization and Trajectory Membership

Greater baseline acute-care utilization was associated with higher odds of membership in declining SSRI adherence trajectories (global Wald χ² = 365.91, 9 degrees of freedom, P < 0.001). For early decline versus sustained high adherence, adjusted odds ratios relative to zero episodes were 1.78 (95% CI, 1.63-1.94) for 1-2 episodes, 2.76 (2.38-3.20) for 3-4 episodes, and 3.88 (3.19-4.71) for at least 5 episodes (**Table 2**).

**Table 2.** Adjusted Associations of Baseline Acute-Care Frequency With First-Year SSRI Adherence Trajectory Membership Among Adults With Major Depressive Disorder.

| **Trajectory / Measure** | **0 episodes** | **1–2 episodes** | **3–4 episodes** | **≥5 episodes** |
|---|---|---|---|---|
| Sustained high coverage |  |  |  |  |
| Adjusted OR (95% CI)<sup>a</sup> | — | — | — | — |
| Standardized probability, % (Δ pp)<sup>b</sup> | 30.98 | 23.81 (−7.17) | 18.68 (−12.30) | 14.41 (−16.57) |
| Early decline to low coverage |  |  |  |  |
| Adjusted OR (95% CI) | Reference | 1.78 (1.63–1.94) | 2.76 (2.38–3.20) | 3.88 (3.19–4.71) |
| Standardized probability, % (Δ pp) | 27.05 | 36.24 (+9.19) | 43.52 (+16.47) | 46.64 (+19.59) |
| Later decline to low coverage |  |  |  |  |
| Adjusted OR (95% CI) | Reference | 1.47 (1.32–1.64) | 1.78 (1.49–2.14) | 2.41 (1.90–3.04) |
| Standardized probability, % (Δ pp) | 14.60 | 16.26 (+1.66) | 15.25 (+0.65) | 15.76 (+1.15) |
| Gradually declining coverage |  |  |  |  |
| Adjusted OR (95% CI) | Reference | 1.14 (1.04–1.25) | 1.40 (1.19–1.64) | 1.88 (1.52–2.32) |
| Standardized probability, % (Δ pp) | 27.36 | 23.68 (−3.68) | 22.55 (−4.81) | 23.19 (−4.17) |

Abbreviations: CI, confidence interval; pp, percentage points; SSRI, selective serotonin reuptake inhibitor.
<sup>a</sup> Global acute-care frequency Wald test: χ<sup>2</sup>(9) = 365.91; P < 0.001.
<sup>b</sup> Values in parentheses represent differences in model-standardized probabilities, expressed in percentage points, relative to patients with no baseline acute-care episodes.
Note: Adjusted odds ratios were estimated using multinomial logistic regression, with sustained high adherence and no baseline acute-care episodes as the reference categories. Models adjusted for age and nonpsychiatric Elixhauser condition count using restricted cubic splines, as well as sex, geographic region, insurance plan type, index year, anxiety, substance use disorder, suicidal ideation or self-harm, chronic pain, and migraine. Model-standardized probabilities were estimated over the observed covariate distribution (N = 19,600). Trajectory membership was treated as fixed in subsequent analyses. Adjusted odds ratios are not applicable to the reference trajectory.

The adjusted odds ratios for later and gradual decline also increased with baseline acute-care frequency. Comparing patients with at least 5 episodes with those with none, model-standardized probabilities were 14.41% versus 30.98% for sustained high adherence (−16.57 percentage points) and 46.64% versus 27.05% for early decline (+19.59 percentage points). Probabilities of later and gradual decline are reported in **Table 2**.

### Concurrent Healthcare Costs

Adjusted annual total healthcare costs were $18,662.59 (95% CI, $17,950.48-$19,402.95) for sustained high adherence, $15,042.28 ($14,523.22-$15,579.88) for early decline, $17,110.96 ($16,310.97-$17,950.19) for later decline, and $18,282.60 ($17,580.64-$19,012.58) for gradual decline (**Table 3**). Relative to sustained high adherence, adjusted differences were −$3,620.31 (95% CI, −$4,396.19 to −$2,844.44), −$1,551.63 (−$2,524.02 to −$579.24), and −$379.99 (−$1,255.09 to $495.10), respectively.

**Table 3.**
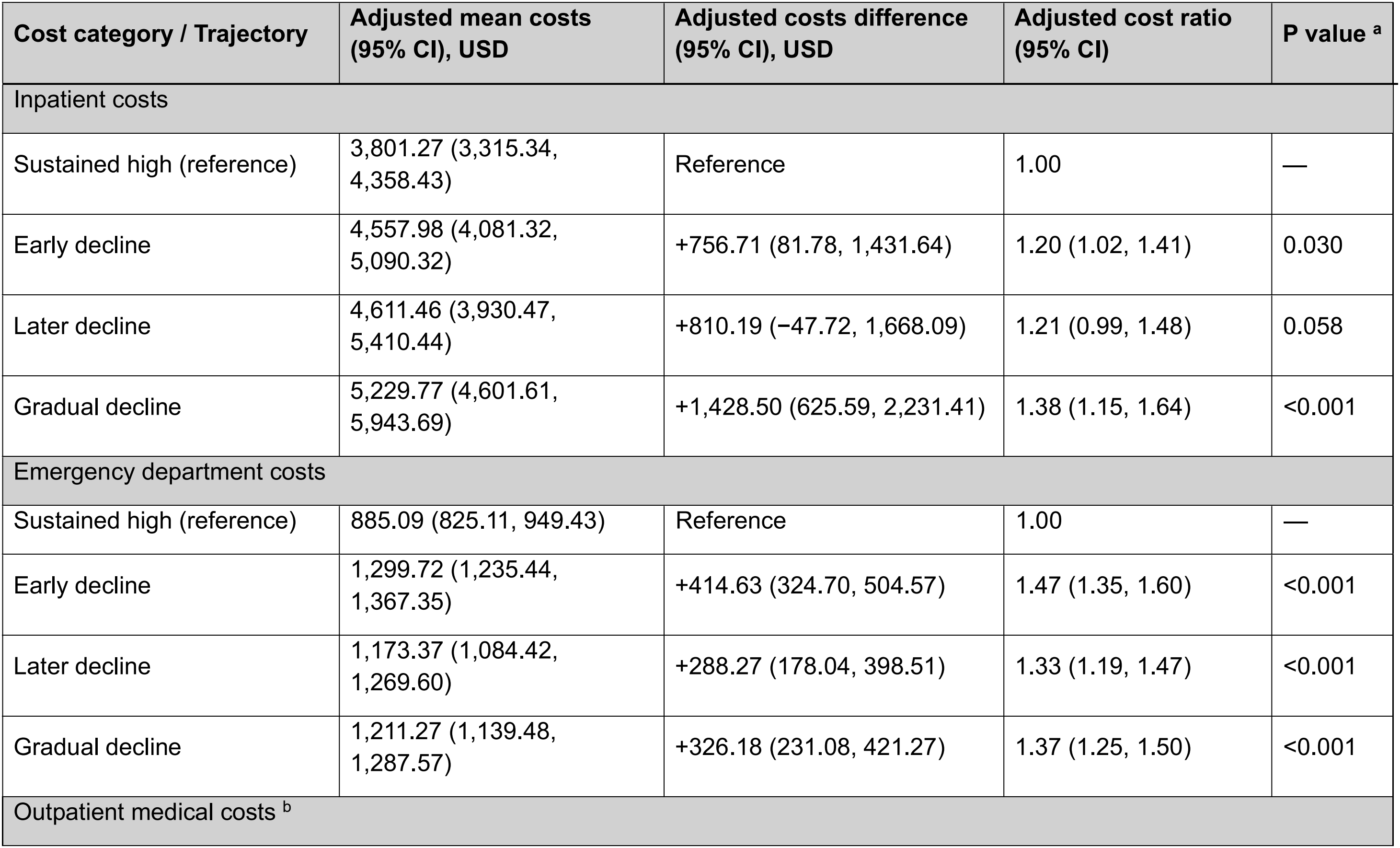
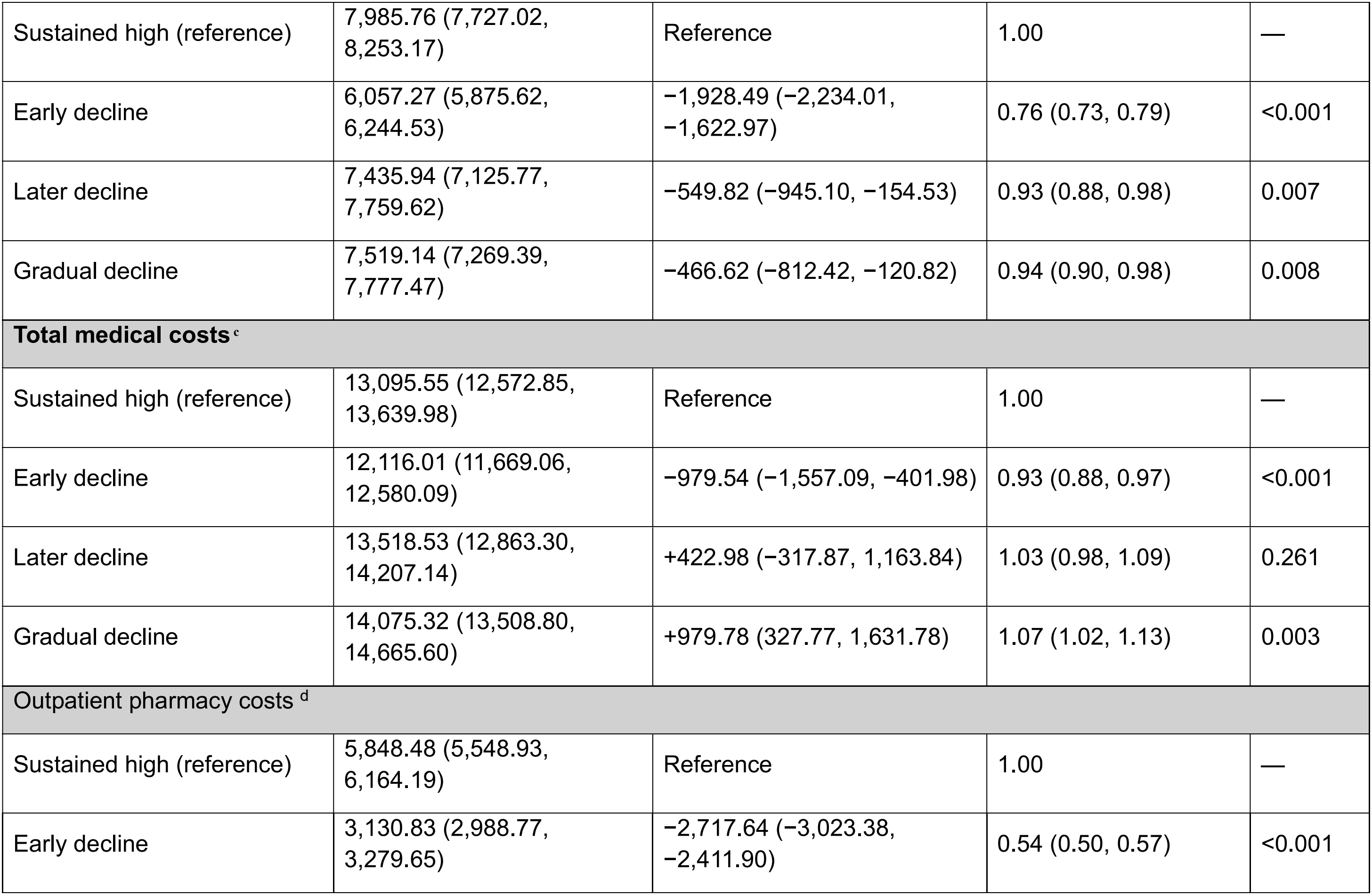
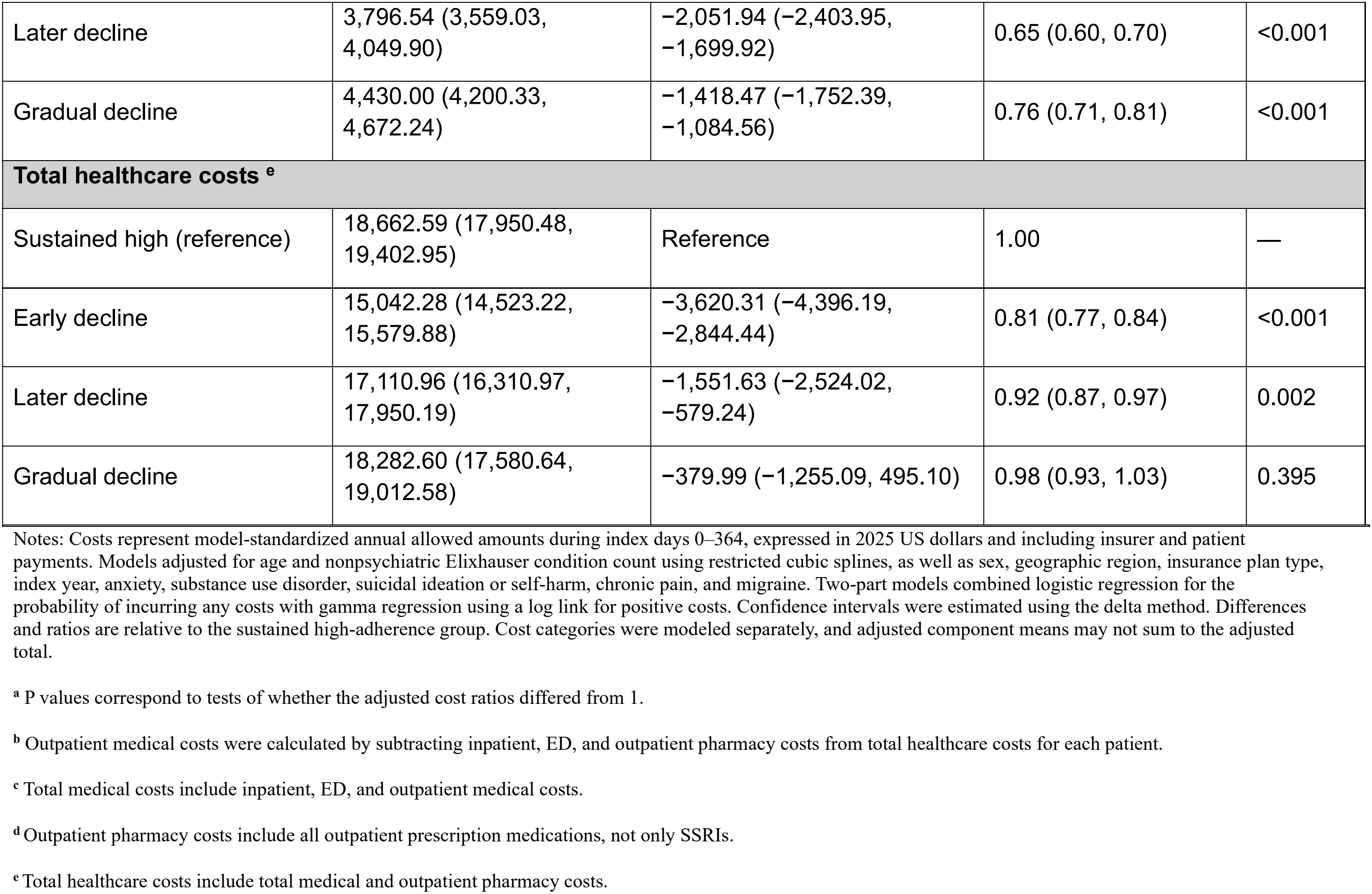
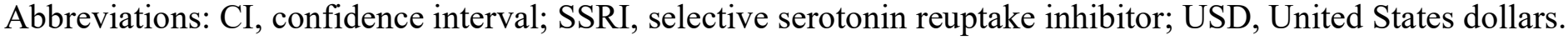
Adjusted First-Year Healthcare Costs, Cost Differences, and Cost Ratios by SSRI Adherence Trajectory Among Adults With Major Depressive Disorder (2025 USD)

| **Cost category / Trajectory** | **Adjusted mean costs (95% CI), USD** | **Adjusted costs difference (95% CI), USD** | **Adjusted cost ratio (95% CI)** | **P value<sup>a</sup>** |
|---|---|---|---|---|
| Inpatient costs |  |  |  |  |
| Sustained high (reference) | 3,801.27 (3,315.34, 4,358.43) | Reference | 1.00 | — |
| Early decline | 4,557.98 (4,081.32, 5,090.32) | +756.71 (81.78, 1,431.64) | 1.20 (1.02, 1.41) | 0.030 |
| Later decline | 4,611.46 (3,930.47, 5,410.44) | +810.19 (−47.72, 1,668.09) | 1.21 (0.99, 1.48) | 0.058 |
| Gradual decline | 5,229.77 (4,601.61, 5,943.69) | +1,428.50 (625.59, 2,231.41) | 1.38 (1.15, 1.64) | <0.001 |
| Emergency department costs |  |  |  |  |
| Sustained high (reference) | 885.09 (825.11, 949.43) | Reference | 1.00 | — |
| Early decline | 1,299.72 (1,235.44, 1,367.35) | +414.63 (324.70, 504.57) | 1.47 (1.35, 1.60) | <0.001 |
| Later decline | 1,173.37 (1,084.42, 1,269.60) | +288.27 (178.04, 398.51) | 1.33 (1.19, 1.47) | <0.001 |
| Gradual decline | 1,211.27 (1,139.48, 1,287.57) | +326.18 (231.08, 421.27) | 1.37 (1.25, 1.50) | <0.001 |
| Outpatient medical costs<sup>b</sup> |  |  |  |  |
| Sustained high (reference) | 7,985.76 (7,727.02, 8,253.17) | Reference | 1.00 | — |
| Early decline | 6,057.27 (5,875.62, 6,244.53) | −1,928.49 (−2,234.01, −1,622.97) | 0.76 (0.73, 0.79) | <0.001 |
| Later decline | 7,435.94 (7,125.77, 7,759.62) | −549.82 (−945.10, −154.53) | 0.93 (0.88, 0.98) | 0.007 |
| Gradual decline | 7,519.14 (7,269.39, 7,777.47) | −466.62 (−812.42, −120.82) | 0.94 (0.90, 0.98) | 0.008 |
| **Total medical costs<sup>c</sup>** |  |  |  |  |
| Sustained high (reference) | 13,095.55 (12,572.85, 13,639.98) | Reference | 1.00 | — |
| Early decline | 12,116.01 (11,669.06, 12,580.09) | −979.54 (−1,557.09, −401.98) | 0.93 (0.88, 0.97) | <0.001 |
| Later decline | 13,518.53 (12,863.30, 14,207.14) | +422.98 (−317.87, 1,163.84) | 1.03 (0.98, 1.09) | 0.261 |
| Gradual decline | 14,075.32 (13,508.80, 14,665.60) | +979.78 (327.77, 1,631.78) | 1.07 (1.02, 1.13) | 0.003 |
| Outpatient pharmacy costs<sup>d</sup> |  |  |  |  |
| Sustained high (reference) | 5,848.48 (5,548.93, 6,164.19) | Reference | 1.00 | — |
| Early decline | 3,130.83 (2,988.77, 3,279.65) | −2,717.64 (−3,023.38, −2,411.90) | 0.54 (0.50, 0.57) | <0.001 |
| Later decline | 3,796.54 (3,559.03, 4,049.90) | −2,051.94 (−2,403.95, −1,699.92) | 0.65 (0.60, 0.70) | <0.001 |
| Gradual decline | 4,430.00 (4,200.33, 4,672.24) | −1,418.47 (−1,752.39, −1,084.56) | 0.76 (0.71, 0.81) | <0.001 |
| **Total healthcare costs<sup>e</sup>** |  |  |  |  |
| Sustained high (reference) | 18,662.59 (17,950.48, 19,402.95) | Reference | 1.00 | — |
| Early decline | 15,042.28 (14,523.22, 15,579.88) | −3,620.31 (−4,396.19, −2,844.44) | 0.81 (0.77, 0.84) | <0.001 |
| Later decline | 17,110.96 (16,310.97, 17,950.19) | −1,551.63 (−2,524.02, −579.24) | 0.92 (0.87, 0.97) | 0.002 |
| Gradual decline | 18,282.60 (17,580.64, 19,012.58) | −379.99 (−1,255.09, 495.10) | 0.98 (0.93, 1.03) | 0.395 |

Notes: Costs represent model-standardized annual allowed amounts during index days 0–364, expressed in 2025 US dollars and including insurer and patient payments. Models adjusted for age and nonpsychiatric Elixhauser condition count using restricted cubic splines, as well as sex, geographic region, insurance plan type, index year, anxiety, substance use disorder, suicidal ideation or self-harm, chronic pain, and migraine. Two-part models combined logistic regression for the probability of incurring any costs with gamma regression using a log link for positive costs. Confidence intervals were estimated using the delta method. Differences and ratios are relative to the sustained high-adherence group. Cost categories were modeled separately, and adjusted component means may not sum to the adjusted total.
**<sup>a</sup>** P values correspond to tests of whether the adjusted cost ratios differed from 1.
**<sup>b</sup>** Outpatient medical costs were calculated by subtracting inpatient, ED, and outpatient pharmacy costs from total healthcare costs for each patient.
**<sup>c</sup>** Total medical costs include inpatient, ED, and outpatient medical costs.
**<sup>d</sup>** Outpatient pharmacy costs include all outpatient prescription medications, not only SSRIs.
**<sup>e</sup>** Total healthcare costs include total medical and outpatient pharmacy costs.
Abbreviations: CI, confidence interval; SSRI, selective serotonin reuptake inhibitor; USD, United States dollars.

ED costs were higher in all three declining adherence groups than in the sustained high-adherence group. Adjusted differences were $414.63 (95% CI, $324.70-$504.57) for early decline, $288.27 ($178.04-$398.51) for later decline, and $326.18 ($231.08-$421.27) for gradual decline. Inpatient costs were also higher for early decline ($756.71; 95% CI, $81.78-$1,431.64) and gradual decline ($1,428.50; $625.59-$2,231.41). The later-decline group had an adjusted difference of $810.19 (95% CI, −$47.72 to $1,668.09).

Outpatient pharmacy costs were lower in each declining adherence group. Adjusted differences from sustained high adherence were −$2,717.64 (95% CI, −$3,023.38 to −$2,411.90) for early decline, −$2,051.94 (−$2,403.95 to −$1,699.92) for later decline, and −$1,418.47 (−$1,752.39 to −$1,084.56) for gradual decline.

Total medical costs were lower for early decline (adjusted difference, −$979.54; 95% CI, −$1,557.09 to −$401.98) and higher for gradual decline ($979.78; $327.77-$1,631.78). The later-decline difference was $422.98 (−$317.87 to $1,163.84). Outpatient medical costs were lower in all three declining adherence groups, with adjusted differences of −$1,928.49 for early decline, −$549.82 for later decline, and −$466.62 for gradual decline (**Table 3**).

## Discussion

In this cohort of 19,600 adults with MDD initiating an SSRI, we identified four distinct adherence trajectories during the first year of treatment. Greater prior acute-care utilization was associated with declining adherence, particularly early decline. Compared with patients with no prior acute-care episodes, those with at least five episodes had nearly four times the adjusted odds of early decline versus sustained high adherence. All three declining adherence groups had higher ED costs and lower outpatient pharmacy costs. However, total healthcare costs were lower in the early- and later-decline groups and did not differ significantly in the gradual-decline group compared with sustained high adherence.

Frequent prior acute-care utilization was associated with early decline after adjustment for demographic and clinical characteristics. Substance use disorder was also more common in the early-decline group. Frequent acute-care utilization may reflect clinical complexity, competing healthcare needs, or difficulties maintaining outpatient treatment. Medication changes during transitions from hospital to outpatient care may also complicate treatment continuity.^14^

Previous research has linked antidepressant adherence and persistence with healthcare utilization and costs.^1^ Ta et al. (2021) found that commercially insured patients with MDD who were nonadherent to antidepressants had higher rates of hospitalization (adjusted incidence rate ratio (aIRR), 1.34; 95% CI, 1.29–1.39) and ED visits (aIRR, 1.43; 95% CI, 1.40–1.45) than adherent patients.^17^ In contrast, Bhandari et al. (2018) reported improved medication adherence following ED visits among adults with depression.^13^ Our study examined acute-care utilization before antidepressant initiation, whereas previous studies examined medication adherence in relation to healthcare encounters.

Group-based trajectory modeling captures longitudinal adherence patterns that annual measures miss.^7,36^ Previous studies have identified distinct antidepressant adherence trajectories in different populations.^6,9,10^ In our commercially insured MDD cohort, the three declining adherence trajectories differed in both the timing of adherence decline and healthcare costs.

Compared with the sustained high-adherence group, the early-decline group had $3,620 lower adjusted annual total healthcare costs despite $415 higher ED costs and $757 higher inpatient costs. The gradual-decline group also had higher ED and inpatient costs, but its total healthcare costs did not differ significantly from those of the sustained high-adherence group. All three declining adherence groups had lower outpatient medical and outpatient pharmacy costs. Pharmacy costs included all outpatient prescription medications, so differences may extend beyond SSRI use. These findings illustrate how total costs can mask spending differences across settings.

Previous studies have reported associations between declining medication adherence and higher healthcare costs. Ta et al. observed higher medical costs among nonadherent or nonpersistent antidepressant users, without a statistically detectable difference in total costs.^17^ Similarly, Olateju et al. (2025) reported higher healthcare costs among patients with declining buprenorphine adherence than among consistently adherent patients with opioid use disorder.^37^ In contrast, our early-decline SSRI group had lower adjusted total costs than the sustained high-adherence group.

Prior acute-care utilization is available at SSRI initiation and was associated with subsequent adherence patterns in our cohort. Bushnell et al. reported limited discrimination for a claims-based model predicting antidepressant persistence among adults with MDD (c-statistic, 0.584).^38^ Future studies could evaluate whether prior acute-care utilization improves the identification of patients at risk of declining adherence.

This study has several limitations. First, SSRI adherence and healthcare costs were measured during the same year, and their temporal relationship remains uncertain. Claims data also lacked information on depression severity, treatment response, patient preferences, and social circumstances that may influence both medication adherence and healthcare costs. Differences in baseline acute-care utilization and healthcare costs may partly account for the observed cost differences, as these variables were not included in the cost models. Second, pharmacy dispensing records measure medication availability rather than actual use, which may introduce adherence misclassification.^39^ Declining SSRI coverage may reflect adverse effects, clinician-directed discontinuation, remission, switching to a non-SSRI antidepressant, or barriers to obtaining medication. Inpatient medication administration was not observed, and inpatient days were included in the PDC calculations. Hospitalizations may therefore have affected the measurement of SSRI adherence.^40^ Third, trajectory membership was assigned using the highest posterior membership probability and treated as fixed in subsequent analyses, without incorporating classification uncertainty into the reported confidence intervals. Requiring continuous enrollment throughout the year after SSRI initiation may have excluded patients who disenrolled or died during follow-up, potentially introducing selection bias. Finally, the study included commercially insured adults aged 18 to 64 years, and cost estimates may differ in older, uninsured, or publicly insured populations.

## Conclusion

Among commercially insured adults with MDD initiating an SSRI, frequent prior acute-care utilization was associated with declining adherence during the first year of treatment. Patients with declining adherence had higher ED costs and lower outpatient pharmacy costs, although differences in total healthcare costs varied across trajectories. Examining costs by type of service provides a more complete assessment of healthcare spending associated with antidepressant adherence.

## Data Availability

The data underlying this study were obtained from IQVIA under a data use agreement and cannot be publicly shared by the authors. The IQVIA PharMetrics Plus Closed Health Plan database is available to qualified researchers through IQVIA, subject to its data access and licensing requirements.

https://www.iqvia.com/locations/united-states/library/fact-sheets/iqvia-pharmetrics-plus

## Author statement

Mu-Chun Chiu: Conceptualization, Methodology, Investigation, Data curation, Formal analysis, Visualization, Writing – original draft, Writing – review & editing, Project administration. Tien Hoang Tran: Conceptualization, Methodology, Investigation, Formal analysis, Validation, Writing – review & editing.

## Data source availability

The data underlying this article was provided by IQVIA with permission under a data use agreement. Per the data use agreement, data will not be shared, but IQVIA PharMetrics® Plus Closed Health Plan claims database is available to investigators for research purposes and can be requested from IQVIA at https://www.iqvia.com/locations/united-states/library/fact-sheets/iqvia-pharmetrics-plus.

## Abbreviations

AHRQ: Agency for Healthcare Research and Quality
AIC: Akaike Information Criterion
BIC: Bayesian Information Criterion
CI: Confidence Interval
ED: Emergency Department
GBTM: Group-Based Trajectory Modeling
ICD-10-CM: International Classification of Diseases, Tenth Revision, Clinical Modification
IQR: Interquartile Range
MDD: Major Depressive Disorder
PDC: Proportion of Days Covered
aIRR: Adjusted Incidence Rate Ratio
SD: Standard Deviation
SSRI: Selective Serotonin Reuptake Inhibitor

